# Grip Strength and Mortality in Older Adults: A Parametric g-Formula Analysis of the Korean Longitudinal Study of Aging

**DOI:** 10.64898/2026.12.19.26370842

**Authors:** Hanyul Lee, Hongsoo Kim, Woojoo Lee

## Abstract

**Background:** Most studies examining grip strength and mortality have relied on single time-point measurements, limiting their ability to capture the dynamic nature of functional aging. This study applied the parametric g-formula to estimate the association between grip strength and all-cause mortality in older adults under a causal framework, explicitly accounting for dynamic interrelationships among functional domains over time.

**Methods:** We analyzed data from 3,768 participants aged 65 years or older from the nationally representative Korean Longitudinal Study of Aging (KLoSA), followed across eight biennial waves. The g-formula was implemented using both non-iterative (NICE) and iterative conditional expectation (ICE) approaches under sustained static hypothetical intervention scenarios alongside baseline-only interventions for comparison. Cox proportional hazards models were also fitted, with hazard ratios converted to risk ratios to facilitate comparison with g-formula estimates.

**Results:** Sustained grip strength impairment was associated with a risk ratio of 1.39 (95% CI 1.28, 1.52) compared with sustained intact grip strength, corresponding to a 13-percentage-point increase in cumulative mortality risk. Maintaining intact grip strength was associated with a 9-percentage-point reduction in cumulative mortality risk compared with the natural course, corresponding to a number needed to treat of approximately 11 to prevent one death during follow-up. A monotonic dose–response relationship was observed for continuous grip strength. Baseline-only analyses yielded attenuated and method-dependent estimates, highlighting that analytic approach meaningfully shapes effect estimates.

**Conclusion:** These findings support dynamic modeling approaches for evaluating functional aging trajectories and suggest the need for future trials to determine whether muscle-strengthening exercise can reduce mortality risk in older adults.

## Introduction

Geriatric health research has increasingly conceptualized functional ability in older adults as a dynamic process rather than a state observed at a single point in time. Reflecting this perspective, the World Health Organization (WHO) introduced the concept of intrinsic capacity, a composite construct of an individual’s functional reserves across multiple domains, and emphasized the importance of tracking trajectories of these domains throughout the aging process.^1^ Accordingly, the focus of geriatric public health has expanded beyond the prevention of specific diseases to include the ongoing monitoring and preservation of functional ability over time.^2, 3^ Moreover, accumulating evidence indicates that different domains of functional ability are interrelated and may influence one another, underscoring the growing need for analytic approaches that explicitly account for the time-varying nature of functional status in later life.^4, 5^

Within this framework, grip strength has been extensively studied in geriatric health research as a proxy for overall muscle strength and nutritional status.^6^ It is widely regarded as an indicator of individual vitality and has been shown to predict a broad range of health outcomes, including all-cause mortality, cardiovascular disease, and metabolic disorders.^7^ However, most existing studies have relied on baseline measurements of grip strength and examined its association with subsequent health outcomes based on a single time point.^8, 9^ Although a few studies have explicitly conceptualized grip strength as a time-varying exposure, such studies remain relatively scarce.

Previous studies that treated grip strength as a time-varying exposure have adopted several strategies, including classifying individuals into distinct trajectory groups, defining exposure based on changes between two or more time points, or summarizing cumulative grip strength using time-weighted measures.^10-15^ Time-dependent Cox models have also been used to incorporate updated information during follow-up.^16-18^ While these approaches leverage longitudinal data, they are limited in their ability to capture dynamic feedback processes between grip strength and other functional domains or between grip strength and health-related behaviors. One exception is the study by López-Bueno et al., which applied a marginal structural model with inverse probability of treatment weighting.^19^ However, that study did not incorporate other domains of functional ability as time-varying covariates and focused on hazard-based estimands. Most previous approaches do not readily support risk-based contrasts between outcomes under the observed natural course and those under specified intervention scenarios, constraining their interpretability for evaluating hypothetical policy-relevant strategies. To address these limitations, the present study adopts a g-formula–based approach that enables the modeling of dynamic interrelationships over time and facilitates interpretation under defined hypothetical interventions.^20, 21^

The primary objective of this study was to estimate the association between time-varying grip strength and all-cause mortality among older adults while accounting for functional and health-related factors that may change over time. To achieve this aim, we applied the parametric g-formula to estimate mortality risks under sustained static intervention scenarios in which grip strength classification was fixed throughout the eight-wave follow-up period. We additionally examined the dose–response relationship by fixing grip strength at selected quantiles of its distribution. For comparison, we also evaluated mortality risks under commonly used baseline-only intervention scenarios. As a secondary objective, we compared g-formula–based risk estimates with those derived from Cox proportional hazards models to assess the extent to which analytic approach shapes effect estimates.

## Methods

### Study population

This study utilized data from the Korean Longitudinal Study of Aging (KLoSA), a nationally representative prospective cohort study of middle-aged and older adults in Korea^22^. The KLoSA was initiated in 2006 with a baseline survey of individuals aged 45 years and older residing in general households across South Korea, excluding Jeju Island. Participants have been followed biennially since baseline. As of 2022, the ninth wave of data collection had been completed. For the present analysis, we used core survey data from waves 1 through 8 and exit interview data from waves 2 through 9 to ascertain deaths occurring after participation in the core survey. Among the 10,254 individuals initially enrolled at wave 1, we restricted the study sample to participants aged 65 years or older at baseline, yielding 4,164 older adults. We further excluded individuals with missing values in any baseline covariates measured at wave 1, resulting in a final baseline analytic sample of 3,768 participants (Figure S1). Participants were followed from baseline until death or censoring.

Individuals who missed a core survey were censored at their last consecutive core survey date if no death was recorded within the subsequent two-year interval. All subsequent observations were excluded, even if they later re-entered the survey. For time-varying covariates measured after baseline, approximately 10% of observations were missing, and these missing values were imputed using the last observation carried forward approach.

### Exposure

The exposure of interest was grip strength, assessed using a handgrip dynamometer and recorded in kilograms. Two measurements were taken in each hand, and among participants with any valid measurement, the maximum value across the four trials was used. In the primary analysis, grip strength was operationalized as a binary variable (impaired vs. intact) at each survey wave, applying predefined sex-specific cut-offs of <28 kg for men and <18 kg for women^23^—thresholds based on the Asian Working Group for Sarcopenia 2019 criteria for Asian older adults. ^24^ Participants at or above these thresholds were classified as having intact grip strength, and those below as impaired. Participants were also classified as impaired if they did not undergo testing because the examiner judged it unsafe, attempted but could not complete it, or could not be tested due to surgery, injury, or severe pain in both hands.

Participants who did not undergo testing for reasons involving the participant’s subjective refusal or preference were coded as missing. To examine the dose–response relationship, grip strength was additionally treated as a continuous exposure in kilograms.

### Outcome

The outcome was all-cause mortality. All-cause mortality was ascertained using the official KLoSA exit interview data from waves 2 through 9. In KLoSA, exit interviews are conducted for deceased participants using proxy informants, such as family members, relatives, or other acquaintances, and include information on the date of death. We assigned the date of death using the reported year, month, and day of death in the exit interview. Deaths were counted as events if the recorded date of death occurred within two years after the participant’s last consecutive core survey. Participants without a recorded death within this interval were censored at the last consecutive core survey date.

### Baseline covariates

The following baseline and time-varying covariates were included in all analytic models unless otherwise specified. Baseline covariates included age, sex, education, home ownership, marital status, and working status. Age was treated as a continuous variable.

### Time-varying covariates

Time-varying covariates included physical activity, alcohol consumption, smoking status, metabolic disease, cardiocerebrovascular disease, vision, hearing, instrumental activities of daily living (IADL), and depressive symptoms. To account for functional and health-related factors, we included vision and hearing as indicators of sensory function, depressive symptoms as an indicator of psychological function, and IADL as an indicator of functional independence that may reflect the consequences of cognitive or locomotor limitations. Detailed variable definitions and coding schemes are provided in Supplementary Table S1.

### Data analysis

Baseline characteristics were summarized using means and standard deviations for continuous variables and counts and percentages for categorical variables. The primary analyses comprised three components. First, we used the parametric g-formula to compare all-cause mortality risks under sustained static hypothetical intervention scenarios in which grip strength classification was fixed as either impaired or intact throughout the eight-wave follow-up period. We implemented the parametric g-formula using both the non-iterative conditional expectation (NICE) and iterative conditional expectation (ICE) approaches.^20, 21^ The NICE approach specifies models for the joint distribution of time-varying covariates, exposure, and outcome, and estimates counterfactual risks through forward simulation. In contrast, ICE estimates counterfactual risks through backward recursion of sequential outcome regressions, without requiring full modeling of the joint distribution of time-varying variables. We estimated risk ratios (RRs) comparing impaired versus intact grip strength, as well as intact grip strength versus the natural course. Confidence intervals were obtained using nonparametric bootstrap, repeating the entire g-formula estimation procedure for each bootstrap sample. The 95% confidence intervals were defined by the 2.5th and 97.5th percentiles of the bootstrap distribution. Variable selection for both ICE and NICE, as well as model specifications for the NICE approach, was guided by a directed acyclic graph (Figure S2). We also estimated hazard ratios (HRs) and 95% confidence intervals using time-dependent Cox proportional hazards models. Additional details on the NICE and ICE implementations and Cox model specification are provided in the Supplementary Methods.

Although time-dependent Cox models incorporate time-updated covariate values, they do not explicitly capture dynamic interrelationships among time-varying variables and therefore target different parameters than the g-formula. This distinction is particularly relevant in the context of functional domains, where multiple domains may evolve jointly over time and interact dynamically. Accordingly, Cox model estimates are presented as a conventional analytic reference reflecting approaches commonly used in prior studies. To facilitate comparison between RRs from g-formula and HRs from Cox models, we applied VanderWeele’s optimal bias-ratio minimax approach.^25^ Detailed methods are provided in the Supplementary Method. To explore effect modification, we also conducted subgroup analyses stratified by age (<75 vs. ≥75 years), sex (female vs. male), and educational attainment (higher vs. lower).

Second, we examined the dose–response relationship between grip strength and all-cause mortality. We fitted sex-stratified NICE and ICE g-formula models treating grip strength as a continuous exposure variable. Within each sex, the 80th percentile of the grip strength distribution was used as the reference value, and RRs were estimated at the 0th, 20th, 40th, and 60th percentiles.

Third, we used g-formula to compare all-cause mortality risks under baseline-only hypothetical interventions. Under these interventions, grip strength impairment status was fixed as either impaired or intact at baseline only, while post-baseline grip strength was allowed to evolve according to its modeled trajectory. We estimated the RR of all-cause mortality over the eight-wave follow-up comparing impaired versus intact grip strength at baseline. For comparison, a baseline Cox proportional hazards model was fitted to estimate the HR for mortality associated with baseline grip strength status. In the baseline Cox model, all covariates were treated as fixed at baseline. The HRs were converted to RRs using the same approach described above, with risk bounds specified based on baseline-only intervention–specific risks. For Cox models, the proportional hazards assumption was assessed using scaled Schoenfeld residuals.

Finally, we conducted sensitivity analyses varying covariate specifications, missing-data approaches, exclusion of early deaths, and functional form assumptions for continuous grip strength. Details of the sensitivity analyses are provided in the Supplementary Methods. This study was exempted from review by the Institutional Review Board of Seoul National University (IRB No. E2602/002-007).

## Results

A total of 3,768 participants were included at baseline and followed for a mean of 9.6 years. The mean age was 72.6 years (SD 6.1), 57.1% were female, and 1,505 participants (39.9%) had impaired grip strength at baseline. Over the eight-wave follow-up period, 1,358 deaths occurred, corresponding to 36.0% of the analytic sample (Table S2). Deaths were more frequent among participants with impaired grip strength at baseline than among those with intact grip strength: 44.5% versus 30.4%. Other baseline characteristics are summarized in Table 1. Missingness was low for most variables, although grip strength consistently had the highest proportion of missing values across all waves (Table S3, S4).

**Table 1.** Baseline characteristics of the study population (N = 3,768), South Korea, 2006-2022. Values are presented as number (%) unless otherwise indicated. Continuous variables are presented as mean (standard deviation). Grip strength impairment was defined according to sex-specific criteria (cutoff values - male: 28kg, female: 18kg). Depressive symptoms were assessed using the Center for Epidemiologic Studies Depression Scale (CES-D). IADL denotes instrumental activities of daily living. Metabolic disease was defined as the presence of hypertension or diabetes mellitus and cardiocerebrovascular disease as a diagnosis of heart disease or cerebrovascular disease.

| **Characteristics** | **N (%)** |
|---|---|
| Grip strength (kg) |  |
| Mean (SD) | 21.9 (9.3) |
| All-cause mortality | 1358 (36.0%) |
| Sex |  |
| Female | 2153 (57.1%) |
| Male | 1615 (42.9%) |
| Age (years) |  |
| Mean (SD) | 72.6 (6.1) |
| Education status |  |
| Middle school | 3080 (81.7%) |
| High school | 209 (5.5%) |
| College or higher | 479 (12.7%) |
| Living in own home |  |
| Yes | 2887 (76.6%) |
| No | 881 (23.4%) |
| Marital status |  |
| Married and Co-living | 2408 (63.9%) |
| Other | 1360 (36.1%) |
| Working |  |
| Yes | 671 (17.8%) |
| No | 3097 (82.2%) |
| Grip strength |  |
| Intact | 2263 (60.1%) |
| Impaired | 1505 (39.9%) |
| Depressive symptoms (CES-D) |  |
| Lower | 2174 (57.7%) |
| Higher | 1594 (42.3%) |
| Hearing |  |
| Fair to very good | 3234 (85.8%) |
| Very poor or poor | 534 (14.2%) |
| Vision |  |
| Fair to very good | 2465 (65.4%) |
| Very poor or poor | 1303 (34.6%) |
| IADL |  |
| Intact | 2960 (78.6%) |
| Help required | 808 (21.4%) |
| Current smoker |  |
| Yes | 593 (15.7%) |
| No | 3175 (84.3%) |
| Alcohol consumption |  |
| Yes | 1090 (28.9%) |
| No | 2678 (71.1%) |
| Physical activity |  |
| Yes | 1226 (32.5%) |
| No | 2542 (67.5%) |
| Metabolic disease |  |
| Yes | 1713 (45.5%) |
| No | 2055 (54.5%) |
| Cardio-cerebrovascular disease |  |
| Yes | 419 (11.1%) |
| No | 3349 (88.9%) |

The NICE implementation adequately reproduced the observed trajectories of time-varying variables, while the ICE approach showed good agreement between predicted and observed outcome patterns (Figure S3 and Figure S4). Under sustained static hypothetical interventions, sustained grip-strength impairment throughout the eight-wave follow-up was associated with higher all-cause mortality (Table 2). In the g-formula NICE analysis, sustained impairment was associated with a RR of 1.39 (95% CI 1.28, 1.52) compared with sustained intact grip strength, corresponding to an absolute increase of 13 percentage points in cumulative mortality risk over follow-up (RD=0.13, 95% CI 0.10, 0.17). When compared with the natural course, a hypothetical intervention maintaining sustained higher grip strength was associated with a reduction in cumulative mortality risk of approximately 9 percentage points (RD= –0.09; 95% CI –0.11, –0.07). ICE estimates were generally consistent with the NICE results with overlapping confidence intervals.

**Table 2.**
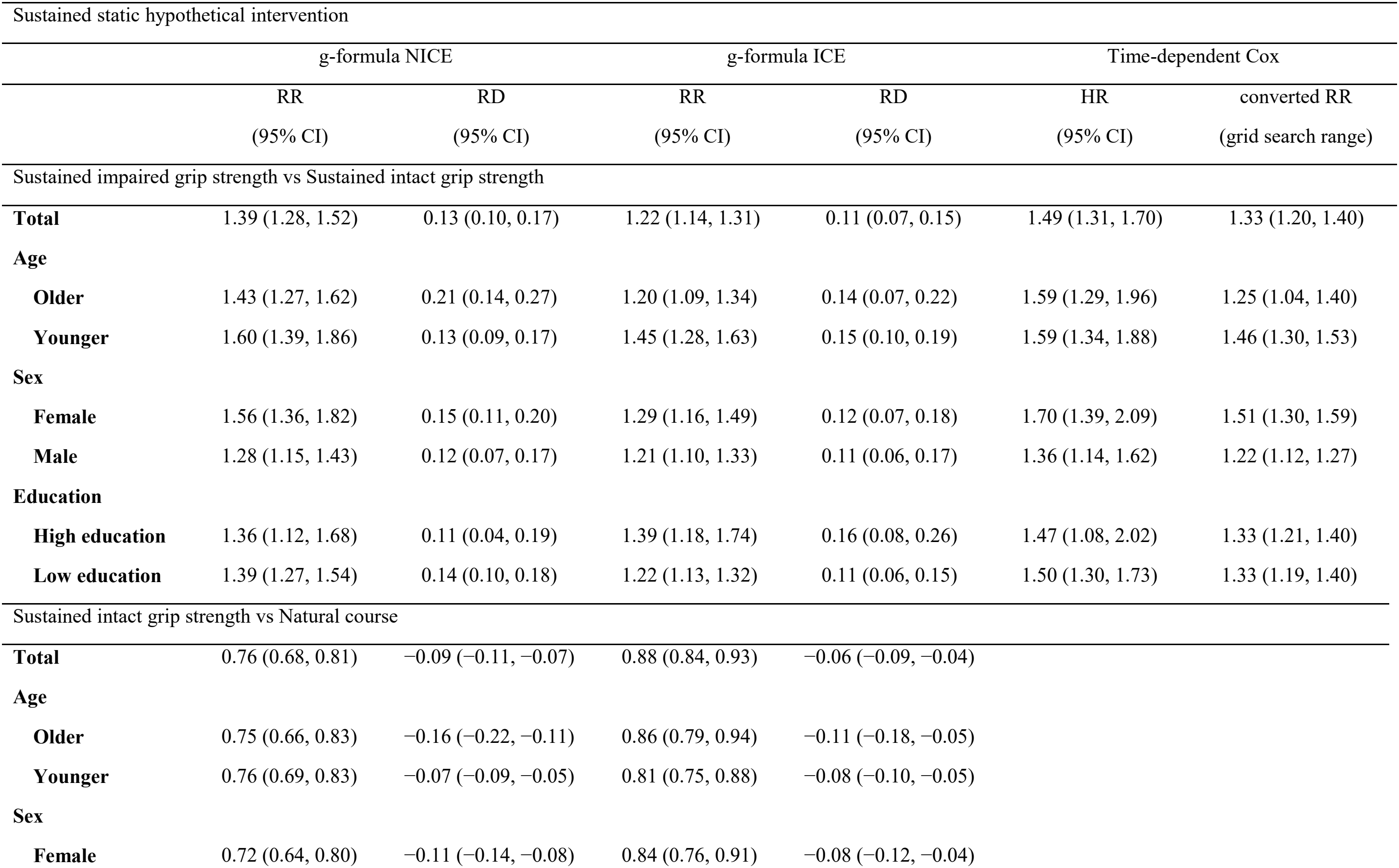
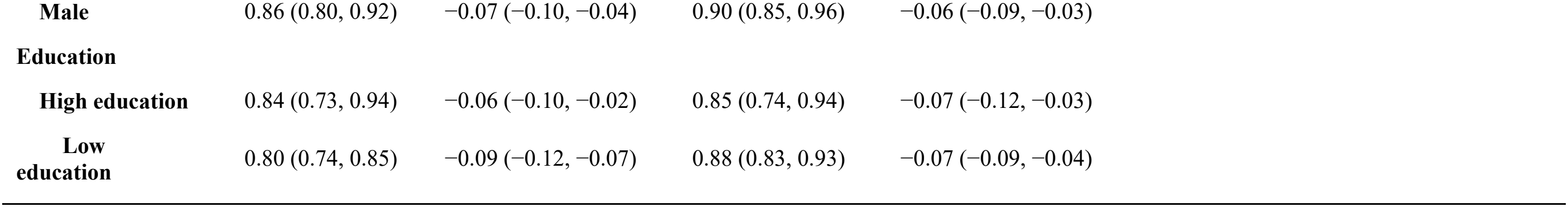
Estimated effects of sustained static grip strength interventions on all-cause mortality, South Korea, 2006-2022. Estimates are presented for sustained impaired versus sustained intact grip strength, and sustained intact grip strength versus the natural course throughout the 16-year follow-up period. Risk ratios (RRs) and risk differences (RDs) derived from the g-formula are based on cumulative mortality risk over follow-up. NICE and ICE denote the non-iterative conditional and iterative conditional expectation estimators, respectively. Hazard ratios (HRs) were obtained from time-dependent Cox proportional hazards models. Converted RRs were derived using the optimal bias-ratio minimax approach, with plausible ranges obtained via a grid-search–based method. Older and younger age groups were defined as ≥75 years and 65–74 years, respectively. High education was defined as completion of more than middle school, and low education as middle school graduation or less. All models were adjusted for baseline covariates, including age, sex, education, home ownership, marital status, and working status, and time-varying covariates, including physical activity, alcohol consumption, smoking status, metabolic disease, cardiocerebrovascular disease, vision, hearing, IADL impairment, and depressive symptoms. The proportional hazards assumption for the time-dependent Cox model was assessed using scaled Schoenfeld residuals and was not satisfied (e.g., employment, p < 0.001; age, p < 0.01).

The findings were broadly consistent across age, sex, and education strata. RRs tended to be larger among younger participants and women, whereas absolute risk differences in the NICE analysis were greater among older adults. Confidence intervals overlapped across strata, suggesting limited evidence of substantial effect modification. For comparison, time-dependent Cox models yielded an HR of 1.49 (95% CI, 1.31, 1.70), and the corresponding converted RR was 1.33 with the grid-based range of 1.20 to 1.40, closely aligned with the g-formula estimates.

When grip strength was treated as a continuous exposure, a clear dose–response relationship with mortality was observed. Using the sex-specific 80th percentile as the reference, progressively lower percentiles (60th, 40th, 20th, and 0th percentiles) were associated with increasing eight-wave cumulative mortality risk in both the g-formula NICE and ICE models (Figure 1; Table 3), demonstrating a monotonic association between grip strength and all-cause mortality.

**Figure 1.**
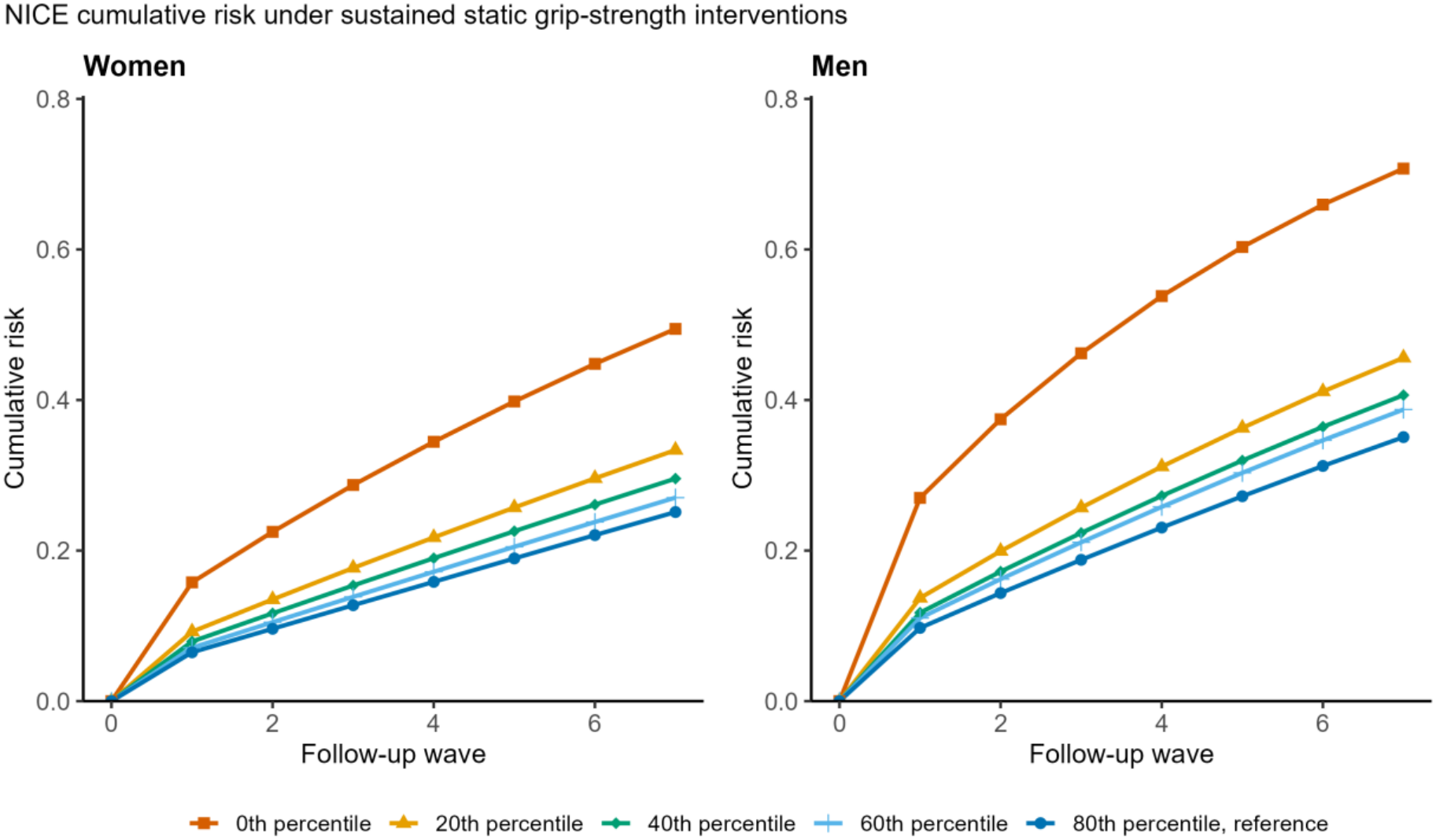
Cumulative mortality risk under sustained static grip strength interventions at selected percentiles (NICE estimates), by sex, South Korea, 2006-2022. Cumulative mortality risk estimated using the parametric g-formula (non-iterative conditional expectation estimator, NICE) under sustained static hypothetical interventions in which grip strength was fixed at the specified percentiles of its sex-specific distribution throughout the 16-year follow-up period. Estimates are shown separately for female and male across follow-up waves. The 80th percentile of the sex-specific grip strength distribution serves as the reference category. All models were adjusted for baseline covariates, including age, sex, education, home ownership, marital status, and working status, and time-varying covariates, including physical activity, alcohol consumption, smoking status, metabolic disease, cardiocerebrovascular disease, vision, hearing, IADL impairment, and depressive symptoms.

**Table 3.** Dose–response relationship between grip strength percentiles and all-cause mortality under sustained static interventions, by sex, South Korea, 2006-2022. NICE and ICE denote the non-iterative conditional and iterative conditional g-formula estimators, respectively. Risk ratios (RRs) were estimated using the parametric g-formula under sustained static hypothetical interventions in which grip strength was fixed at the specified percentiles of its sex-specific distribution throughout the 16-year follow-up period. All estimates are based on cumulative mortality risk over follow-up. The reference category corresponds to the 80th percentile of the sex-specific grip strength distribution. All models were adjusted for baseline covariates, including age, education, home ownership, marital status, and working status, and time-varying covariates, including physical activity, alcohol consumption, smoking status, metabolic disease, cardiocerebrovascular disease, vision, hearing, IADL impairment, and depressive symptoms.

|  | Female |  | Male |  |
|  | NICE | ICE | NICE | ICE |
|---|---|---|---|---|
| 60 percentile | 1.09 (1.06, 1.11) | 1.06 (1.02, 1.10) | 1.11 (1.08, 1.15) | 1.07 (1.04, 1.09) |
| 40 percentile | 1.20 (1.14, 1.26) | 1.10 (1.03, 1.16) | 1.17 (1.12, 1.23) | 1.10 (1.06, 1.14) |
| 20 percentile | 1.37 (1.26, 1.49) | 1.19 (1.06, 1.30) | 1.33 (1.23, 1.45) | 1.18 (1.12, 1.26) |
| 0 percentile | 2.12 (1.74, 2.52) | 1.77 (1.37, 2.25) | 2.11 (1.75, 2.55) | 1.59 (1.44, 1.81) |

Under the baseline-only hypothetical intervention, impaired grip strength was associated with a modestly higher eight-wave cumulative mortality risk compared with intact grip strength. The estimated RRs were 1.06 (95% CI 1.04, 1.07) in the g-formula NICE analysis and 1.03 (95% CI 1.01, 1.04) in the g-formula ICE analysis (Table 4). In the baseline Cox proportional hazards model, baseline grip strength impairment was associated with higher mortality (HR 1.27; 95% CI 1.13, 1.42). When this HR was converted using the optimal bias-ratio minimax approach, the corresponding RR was 1.18, with a grid-based plausible range of 1.13 to 1.21.

**Table 4.**
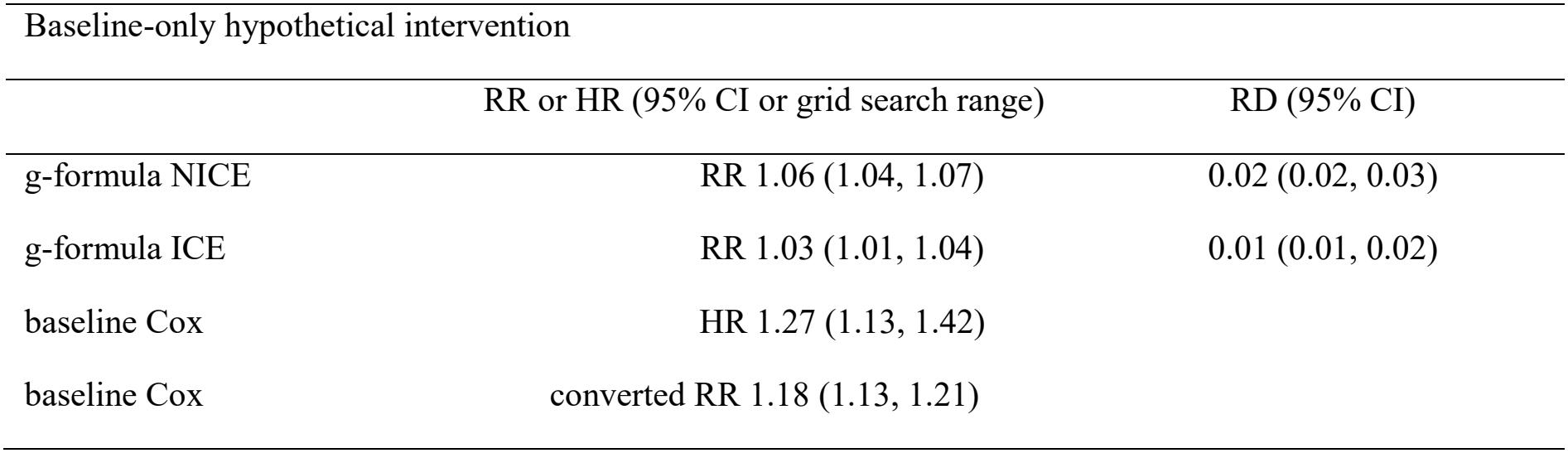
Estimated effects of baseline-only grip strength interventions on all-cause mortality, South Korea, 2006-2022. Estimates are presented for baseline impaired versus baseline intact grip strength under a baseline-only hypothetical intervention over the 16-year follow-up period. Risk ratios (RRs) and risk differences (RDs) derived from the g-formula are based on cumulative mortality risk over follow-up. NICE and ICE denote the non-iterative conditional and iterative conditional expectation estimators, respectively. Hazard ratios (HRs) were obtained from baseline Cox proportional hazards models. Converted RRs were derived using the optimal bias-ratio minimax approach, with plausible ranges obtained via a grid-search–based method. The g-formula models were adjusted for baseline covariates, including age, sex, education, home ownership, marital status, and working status, and time-varying covariates, including physical activity, alcohol consumption, smoking status, metabolic disease, cardiocerebrovascular disease, vision, hearing, IADL impairment, and depressive symptoms. The Cox models were adjusted for the same covariates measured at baseline. The proportional hazards assumption for the baseline Cox model was assessed using scaled Schoenfeld residuals and was not satisfied (global test χ^2^ = 58.97, df = 17, p < 0.001).

| Baseline-only hypothetical intervention |  |  |
|  | RR or HR (95% CI or grid search range) | RD (95% CI) |
|---|---|---|
| g-formula NICE | RR 1.06 (1.04, 1.07) | 0.02 (0.02, 0.03) |
| g-formula ICE | RR 1.03 (1.01, 1.04) | 0.01 (0.01, 0.02) |
| baseline Cox | HR 1.27 (1.13, 1.42) |  |
| baseline Cox | converted RR 1.18 (1.13, 1.21) |  |

Results from sensitivity analyses were largely consistent with the primary findings (Table S5, S6).

## Discussion

This study is among the first to examine the mortality implications of grip strength within a framework that explicitly models the dynamic processes of functional aging and evaluates risk contrasts under hypothetical intervention scenarios. Under sustained static hypothetical interventions, participants with impaired grip strength experienced a 13–percentage-point higher cumulative mortality risk compared with those with sustained intact grip strength, whereas maintaining intact grip strength was associated with an absolute reduction of approximately 9 percentage points in cumulative mortality risk relative to the observed natural course. These findings were robust across two implementations of the parametric g-formula (NICE and ICE). Importantly, treating grip strength as a continuous exposure revealed a clear monotonic dose–response relationship, with progressively lower grip strength percentiles associated with increasing mortality risk in both women and men. In contrast, baseline-only intervention analyses yielded substantially attenuated and more method-dependent associations, with g-formula–based RRs indicating more modest effects than those suggested by baseline Cox models.

Direct comparisons with prior studies are limited, as few investigations have explicitly modelled time-varying associations among functional domains. One notable exception is the study by López-Bueno et al., which applied a marginal structural model with inverse probability of treatment weighting and reported an HR of 0.97 for all-cause mortality per 5-kg increase in grip strength.^19^ However, that study was grounded in a different conceptual framework and did not treat other domains of functional ability as time-varying covariates. It also focused on hazard-based estimands, thereby addressing a different research objective and inferential target than the present study. Most other existing evidence has relied on time-dependent Cox models. Previous time-dependent Cox studies have reported higher mortality among older adults with lower grip strength, with estimates varying across populations and exposure contrasts. For example, López-Bueno et al. reported HRs of 2.43 in men and 2.63 in women across 28 European countries when comparing the lowest with the third tertile of grip strength, while Chua et al. observed an HR of 2.05 comparing the lowest and highest quartiles in an Asian population. Kim et al., using the same underlying cohort as the present study, reported HRs of 1.87 and 1.44 for the lowest and second tertiles, respectively.^16-18^ Despite differences in modeling strategies and exposure contrasts, the magnitude of our estimates appears broadly comparable to these findings, particularly those from Asian populations. The subgroup patterns observed in our analyses are broadly similar to prior studies reporting stronger relative associations in younger age groups and women.^8, 15, 26, 27^ The larger absolute risk differences observed among older adults likely reflect the higher underlying baseline mortality risk at older ages, whereby comparable relative effects translate into greater absolute risk differences. Moreover, the monotonic dose–response pattern observed in our analyses aligns with results from a large meta-analysis including approximately two million participants.^8^

In our analysis, effect estimates using g-formula under sustained static hypothetical interventions were markedly larger than those obtained under baseline-only hypothetical interventions. This discrepancy underscores the importance of considering the dynamic nature of grip strength over time. Importantly, analyses that rely solely on baseline grip strength status may be difficult to interpret, as individuals classified into the same exposure group may follow heterogeneous trajectories during follow-up. Differences between baseline Cox and g-formula estimates under baseline-only interventions further illustrate contrasts in modeling assumptions and target quantities. The g-formula simulates the joint evolution of time-varying exposures and covariates over follow-up and estimates population-average risk contrasts under specified intervention regimes. In contrast, baseline Cox models rely on exposure and covariates measured at a single time point and estimate HRs within the evolving at-risk population under the proportional hazards assumption. In the context of grip strength, this assumption may not fully accommodate temporal variation in the association between baseline grip strength and mortality. Indeed, the assumption was not supported in our analysis based on the scaled Schoenfeld residual. Although estimates from time-dependent Cox models and the g-formula under sustained static interventions were broadly similar, this convergence should be interpreted as context-specific rather than as evidence of general equivalence between the two approaches.^28-30^ In particular, the g-formula may be especially informative in the presence of exposure-affected time-varying covariates.

Our risk-based estimates of grip strength and all-cause mortality may offer particular value for policy-relevant interpretation. While grip strength is widely recognized as a prognostic marker, its relevance for population health policy depends on whether sustained preservation translates into meaningful improvements in health outcomes. In our analysis, maintaining intact grip strength over time was associated with an absolute reduction of approximately 9 percentage points in cumulative mortality risk compared to the natural course— corresponding to a number needed to treat of roughly 11 to prevent one death during follow-up. Our results also suggest that the prognostic value of grip strength lies less in a single measurement and more in its sustained maintenance over time, reinforcing strategies that prioritize longitudinal monitoring and preservation of functional capacity in later life.^31^ Nevertheless, as our findings are based on hypothetical intervention scenarios, future studies evaluating real-world interventions aimed at maintaining grip strength are needed to determine whether the estimated benefits can be achieved in practice.

Although informative, our study has limitations. First, causal inference using the g-formula relies on identification assumptions, including positivity, consistency, sequential exchangeability, independent censoring, and correct model specification.^21^ We used a directed acyclic graph to guide covariate adjustment, but residual confounding by unmeasured factors cannot be excluded. Further studies incorporating more detailed functional assessments, as well as clinical and medication histories, may help reduce the potential for residual confounding. Informative loss to follow-up due to unobserved health conditions may also have violated the independent censoring assumption. Model misspecification remains possible, particularly for the NICE implementation, although complementary ICE analyses yielded broadly consistent results.^20^ Second, the use of last observation carried forward for time-varying variables may have introduced measurement error, particularly by failing to capture deterioration in grip strength or other health-related covariates shortly before death. This concern may be particularly relevant for grip strength, as missing measurements may reflect poorer health status related to mortality risk. Although participants unable to complete grip-strength testing for health- or safety-related reasons were classified as impaired, residual bias due to missing grip-strength data remains possible.

However, sensitivity analyses using alternative missing-data strategies yielded comparable results. Third, as this study used data from a Korean population, the generalizability of the findings to other sociocultural contexts may be limited. Fourth, although our analysis was motivated by the intrinsic capacity framework, the available measures may not capture the full clinical spectrum of functional capacity in older adults. In particular, IADL may partly reflect consequences of cognitive or locomotor limitations but is not a direct measure of either domain. Direct measures commonly used for these domains, such as the Mini-Mental State Examination for cognition and gait speed for locomotion, were unavailable, leaving potential residual confounding by incompletely measured functional health. Fifth, mortality information was based on proxy-reported exit interviews rather than direct linkage to national death registry records; thus, incomplete ascertainment of deaths or errors in reported dates of death cannot be fully excluded.

By modeling the dynamic interplay between grip strength and other functional factors within a g-formula framework, this study provides risk-based estimates that are directly interpretable under hypothetical intervention scenarios. These findings suggest that grip strength may be a useful marker for identifying individuals at higher cumulative mortality risk. More broadly, our results highlight the importance of accounting for the time-varying nature of functional abilities when evaluating ageing trajectories. As geriatric health policy increasingly shifts toward preserving functional trajectories rather than addressing single time-point deficits, dynamic modeling frameworks may offer a useful tool for aligning epidemiologic evidence with actionable prevention strategies.

## Data Availability

The data used in this study are from the Korean Longitudinal Study of Aging (KLoSA), conducted by the Korea Employment Information Service (KEIS). KLoSA data are publicly available to registered users through the KEIS website: https://survey.keis.or.kr/eng/klosa/klosa01.jsp.

## Acknowledgements

The authors have no acknowledgements to declare.

## Funding Statement

This work was supported by the Basic Science Research Program through the National Research Foundation of Korea (NRF) funded by the Ministry of Education (grant number RS-2025-25432044), awarded to H.L. This study was supported by the National Research Foundation of Korea (NRF) grant funded by the Korea government (MSIT) (RS-2026-25491141), awarded to W.L. This work was partly supported by Institute of Information & communications Technology Planning & Evaluation (IITP) grant funded by the Korea government (MSIT) (grant number RS-2025-02304335, Precision Multimorbidity Prediction and Prevention Technology Using AI Digital Biomarkers for Intrinsic Capacity), awarded to W.L. and H.K.

## Competing interests

None declared.

## Notes

### Competing Interest Statement

The authors have declared no competing interest.

### Author Declarations

This study was exempted from review by the Institutional Review Board of Seoul National University (IRB No. E2602/002-007).

