## Supplementary Material for "Grip Strength and Mortality in Older Adults: A Parametric g-Formula Analysis of the Korean Longitudinal Study of Aging"

**Korean Longitudinal Study of Aging – Supplemental Material**

**Supplementary Methods**

Hazard ratio-to-risk ratio conversion

To facilitate comparison between RRs from g-formula and HRs from Cox models, we applied VanderWeele’s optimal bias-ratio minimax approach ^1^. Let $p_{0}$ denote the risk when grip strength was intact at baseline and $p_{1}$ the risk when grip strength was impaired at baseline. Assuming that $w\leq p_{0}\leq p_{1}\leq u$, this approach uses the estimated HR together with risk bounds $w$ and $u$ to derive a plausible RR. To conservatively specify these bounds, the lower bound $w$ was defined as the minimum estimated risk across all sustained intervention scenario-specific risks obtained from both the ICE and NICE g-formula analyses, minus 0.10, and the upper bound $u$ as the corresponding maximum estimated risk plus 0.10. This margin was chosen to allow for uncertainty beyond the modeled intervention scenarios. A grid search was conducted over this risk range to identify the range of RRs compatible with the observed HR by allowing $p_{0}$ and $p_{1}$ to vary within the specified bounds.

Specification of cox proportional hazards models

The time origin was the baseline interview date, and follow-up time was measured in years. In the time-dependent Cox model, the analytic data were arranged in counting-process format, with each record representing the interval between consecutive survey interviews. Thus, the unit of analysis for the time-dependent Cox model was the person-interval record. On the analysis time scale, the start and stop times indicated the beginning and end of each interval, respectively, measured as years since baseline. Specifically, the start time corresponded to the current interview date, and the stop time corresponded to the next interview date. For each participant’s final record, the stop time was set to the date of death for participants with recorded events and to the last consecutive core survey date for participants who were censored. The event indicator was coded as 1 only for the final interval in which death occurred and 0 otherwise. Consistent with the biennial survey structure, death was counted as an event only when it occurred within two years after the last consecutive core survey; deaths occurring later were censored at the last consecutive core survey date.

NICE and ICE approaches

The NICE approach requires specification of models for the joint distribution of time-varying confounders, treatment, and outcomes, and estimates counterfactual outcomes through simulation based on these models. In contrast, the ICE approach implements the g-formula by sequentially estimating conditional expectations of the outcome through backward recursion over the observation period. By relying only on a sequence of outcome regression models rather than modeling the full joint distribution of time-varying variables, ICE is generally less vulnerable to model misspecification for time-varying confounders and treatment models, thereby providing a complementary implementation of the g-formula. We estimated risk ratios (RRs) comparing impaired versus intact grip strength, as well as intact grip strength versus the natural course of grip strength classification. The natural course risk represented the risk under no hypothetical intervention, implemented via forward simulation from the observed baseline data (NICE) or backward recursion of conditional expectations under the observed covariate history (ICE).

Sensitivity analyses

Sensitivity analyses were conducted to assess the robustness of the primary findings. First, to evaluate sensitivity to model specification, we re-estimated the effects using the g-formula treating disease variables as baseline covariates rather than as time-varying covariates. Second, to account for potential residual confounding, we expanded the covariate set to include activities of daily living, liver disease, arthritis, cancer, and lung disease. Liver disease, arthritis, cancer, and lung disease were defined based on self-reported physician diagnosis, and impaired activities of daily living was defined as requiring partial or complete assistance in at least one activity. Third, to examine robustness to the handling of missing time-varying covariate data, we repeated analyses using alternative missing-data strategies. In the complete-case approach, participants were censored at the time any covariate became missing. In the two linear interpolation approaches, intermittent missing values were imputed using within-subject linear interpolation based on the closest preceding and following non-missing observations. Remaining unresolved missing values were then handled in two ways: in linear interpolation approach 1, they were imputed using last observation carried forward; in linear interpolation approach 2, participants were censored at the time such unresolved missingness occurred. Fourth, to examine the potential influence of reverse causation due to pre-existing illness or frailty, we repeated the primary analysis after excluding deaths that occurred within the early follow-up period. Specifically, we conducted analyses excluding deaths within 3 months, 6 months, 1 year, and 2 years after baseline. Fifth, to assess the sensitivity of the dose–response analysis to functional form assumptions, we fitted NICE models incorporating restricted cubic splines for grip strength in the outcome model, allowing for potential nonlinear associations.

**Table S1. Operational definitions and coding schemes for study covariates.**

| **Variable** | **Definition** | **Coding** |
| --- | --- | --- |
| Sex | Biological sex of the participant | Female / Male |
| Education status | Highest educational attainment | Middle school graduate or less / High school graduate / College or higher |
| Marital status | Current marital status and cohabitation with spouse | Married and cohabiting with spouse / Other |
| Working | Engagement in economic activity at the time of survey | Yes (currently working) / No (not working) |
| Depressive symptoms | Assessed using the 7-item Center for Epidemiologic Studies Depression Scale (CES-D) | Impaired (score ≥ 8) / Intact (score < 8)^2^ |
| Hearing | Self-reported hearing status on a five-point scale (very good, good, fair, poor, very poor) | Impaired (poor or very poor) / Intact (very good, good, fair) |
| Vision | Self-reported vision status on a five-point scale (very good, good, fair, poor, very poor) | Impaired (poor or very poor) / Intact (very good, good, fair) |
| Instrumental Activities of Daily Living (IADL) | Instrumental Activities of Daily Living assessed using 10 items | Impaired (partial assistance in ≥1 item) / Intact (no assistance in all items) |
| Current smoker | Current smoking status | Yes / No |
| Alcohol consumption | Current alcohol consumption | Yes / No |
| Physical activity | Participation in regular exercise | Yes / No |
| Metabolic disease | self-reported physician diagnosis of hypertension or diabetes mellitus | Yes / No |
| Cardio-cerebrovascular disease | self-reported physician diagnosis of heart disease or cerebrovascular disease | Yes / No |

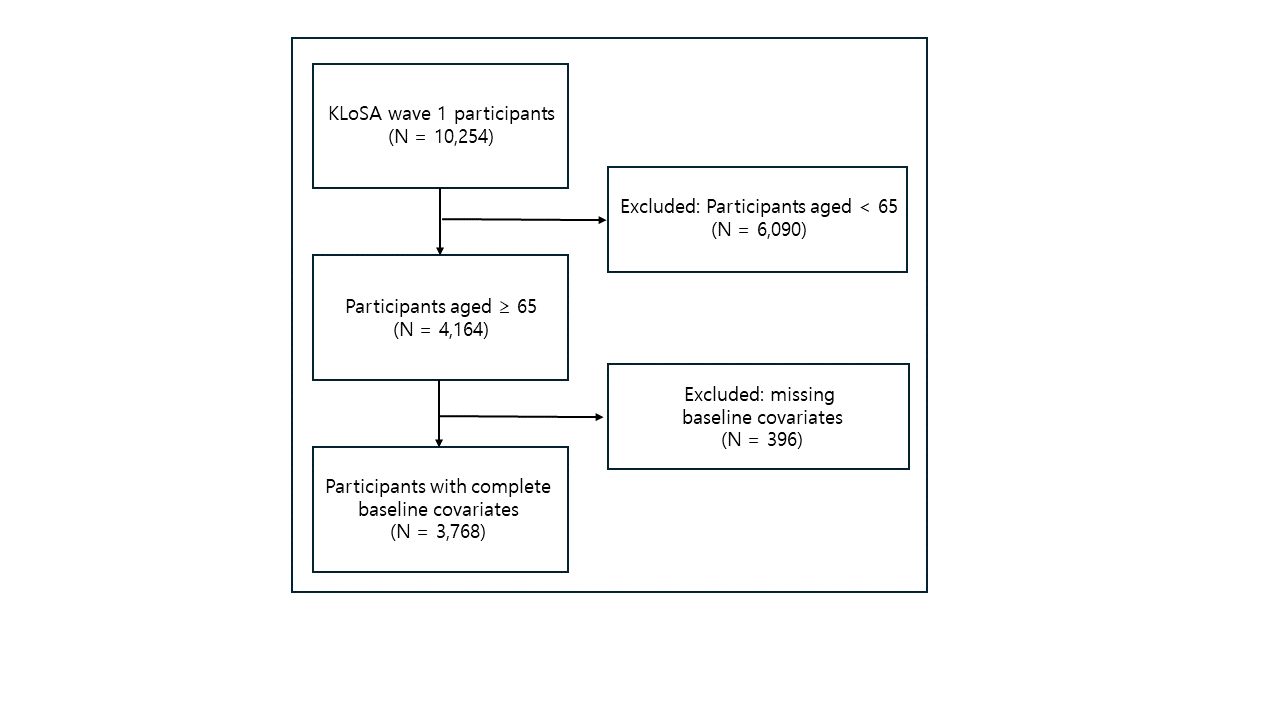

**Figure S1. Flow diagram of study participation**

| **Wave** | **Eligible at start of interval, n** | **Lost to follow-up/censored, n** | **Deaths during interval, n** | **Remaining under follow-up, n** | **Censored during interval, %** | **Not censored during interval, %** | **Cumulative non-censored, %** |
| --- | --- | --- | --- | --- | --- | --- | --- |
| 1 | 3,768 | 431 | 117 | 3,220 | 11.44 | 88.6 | 88.6 |
| 2 | 3,220 | 212 | 191 | 2,817 | 6.58 | 93.4 | 82.9 |
| 3 | 2,817 | 141 | 167 | 2,509 | 5.01 | 95.0 | 79.2 |
| 4 | 2,509 | 114 | 176 | 2,219 | 4.54 | 95.5 | 76.2 |
| 5 | 2,219 | 105 | 177 | 1,937 | 4.73 | 95.3 | 73.4 |
| 6 | 1,937 | 106 | 186 | 1,645 | 5.47 | 94.5 | 70.6 |
| 7 | 1,645 | 92 | 188 | 1,365 | 5.59 | 94.4 | 68.1 |
| 8 | 1,365 | 0 | 156 | 1,209 | 0 | **-** | **-** |
| Total |  | 1,201 | 1,358 |  |  |  |  |

**Table S2. Participant follow-up status, loss to follow-up, and deaths by wave.**

| **Variable** | **Missing at baseline (%)** |
| --- | --- |
| Grip strength | 8.74 |
| Depressive symptoms | 0.77 |
| Vision | 0.17 |
| Living in own home | 0.14 |
| Current smoker | 0.02 |
| Sex | 0 |
| Age | 0 |
| Marital status | 0 |
| Education status | 0 |
| Working | 0 |
| Hearing | 0 |
| IADL | 0 |
| Alcohol consumption | 0 |
| Physical activity | 0 |
| Metabolic disease | 0 |
| Cardio-cerebrovascular disease | 0 |

**Table S3. Missing data at baseline among the 4,164 participants eligible before exclusion of those with missing baseline covariates, n (%).**

| **Variable** | **Wave 2** | **Wave 3** | **Wave 4** | **Wave 5** | **Wave 6** | **Wave 7** | **Wave 8** |
| --- | --- | --- | --- | --- | --- | --- | --- |
| Grip strength | 277 (8.6) | 326 (11.6) | 347 (13.8) | 378 (17.0) | 358 (18.5) | 335 (20.4) | 266 (19.5) |
| Physical activity | 0 (0.0) | 0 (0.0) | 0 (0.0) | 0 (0.0) | 0 (0.0) | 0 (0.0) | 0 (0.0) |
| Alcohol consumption | 0 (0.0) | 0 (0.0) | 0 (0.0) | 0 (0.0) | 0 (0.0) | 0 (0.0) | 0 (0.0) |
| Smoking status | 0 (0.0) | 0 (0.0) | 0 (0.0) | 0 (0.0) | 0 (0.0) | 0 (0.0) | 0 (0.0) |
| Metabolic disease | 0 (0.0) | 0 (0.0) | 0 (0.0) | 0 (0.0) | 0 (0.0) | 0 (0.0) | 0 (0.0) |
| Cardiocerebrovascular disease | 12 (0.4) | 13 (0.5) | 12 (0.5) | 4 (0.2) | 6 (0.3) | 8 (0.5) | 10 (0.7) |
| Vision | 7 (0.2) | 6 (0.2) | 7 (0.3) | 16 (0.7) | 12 (0.6) | 12 (0.7) | 7 (0.5) |
| Hearing | 0 (0.0) | 0 (0.0) | 0 (0.0) | 0 (0.0) | 0 (0.0) | 0 (0.0) | 0 (0.0) |
| IADL status | 0 (0.0) | 0 (0.0) | 0 (0.0) | 0 (0.0) | 0 (0.0) | 0 (0.0) | 0 (0.0) |
| Depressive symptoms | 17 (0.5) | 16 (0.6) | 17 (0.7) | 0 (0.0) | 0 (0.0) | 0 (0.0) | 0 (0.0) |

**Table S4. Missing data by wave for time-varying variables included in the analysis, n (%).** Percentages were calculated among participants followed up at each wave.

|  | **g-formula NICE** | | **g-formula ICE** | | |
| --- | --- | --- | --- | --- | --- |
|  | **RR (95% CI)** | **RD (95% CI)** | | **RR (95% CI)** | **RD (95% CI)** |
| **Original results** | 1.39 (1.28, 1.52) | 0.13 (0.10, 0.17) | | 1.22 (1.14, 1.31) | 0.11 (0.07, 0.15) |
| **Disease as baseline** | 1.40 (1.29, 1.53) | 0.13 (0.10, 0.17) | | 1.23 (1.14, 1.31) | 0.11 (0.07, 0.15) |
| **Additional confounders** | 1.38 (1.28, 1.49) | 0.13 (0.10, 0.16) | | 1.23 (1.14, 1.33) | 0.11 (0.07, 0.15) |
| **Complete case-only** | 1.54 (1.37, 1.75) | 0.14 (0.11, 0.18) | | 1.24 (1.13, 1.38) | 0.11 (0.06, 0.16) |
| **Interpolation 1** | 1.37 (1.26, 1.51) | 0.13 (0.10, 0.16) | | 1.24 (1.15, 1.33) | 0.12 (0.08, 0.15) |
| **Interpolation 2** | 1.58 (1.41, 1.80) | 0.15 (0.12, 0.19) | | 1.27 (1.15, 1.39) | 0.11 (0.07, 0.16) |
| **Early deaths excluded – 3mo** | 1.39 (1.29, 1.52) | 0.13 (0.11, 0.17) | | 1.23 (1.14, 1.33) | 0.11 (0.07, 0.15) |
| **Early deaths excluded – 6mo** | 1.40 (1.29, 1.53) | 0.14 (0.11, 0.17) | | 1.23 (1.15, 1.32) | 0.11 (0.07, 0.15) |
| **Early deaths excluded – 1yr** | 1.42 (1.30, 1.56) | 0.14 (0.11, 0.17) | | 1.24 (1.15, 1.32) | 0.11 (0.08, 0.15) |
| **Early deaths excluded – 2yr** | 1.47 (1.34, 1.61) | 0.15 (0.11, 0.18) | | 1.24 (1.16, 1.35) | 0.12 (0.08, 0.16) |

**Table S5. Sensitivity analyses of the sustained static intervention comparing impaired versus intact grip strength using the parametric g-formula, South Korea, 2006-2022**
This table presents sensitivity analyses for the sustained static hypothetical intervention comparing sustained intact grip strength with sustained impaired grip strength. Risk ratios (RRs) and risk differences (RDs) with 95% confidence intervals were estimated using both the non-iterative conditional expectation (NICE) and iterative conditional expectation (ICE) implementations of the parametric g-formula. “Disease as baseline” indicates analyses in which disease variables were treated as baseline covariates rather than time-varying covariates. “Additional confounders” indicates analyses further adjusted for activities of daily living, liver disease, arthritis, cancer, and lung disease. Liver disease, arthritis, cancer, and lung disease were defined based on self-reported physician diagnosis, and impaired activities of daily living was defined as requiring partial or complete assistance in at least one activity. “Complete case-only” indicates analyses in which participants were censored at the first wave in which any covariate became missing. “Interpolation 1” indicates analyses in which intermittent missing values were imputed using within-subject linear interpolation based on the closest preceding and following non-missing observations, and remaining missing values were imputed using last observation carried forward. “Interpolation 2” indicates analyses in which intermittent missing values were imputed using within-subject linear interpolation, whereas participants with subsequent unresolved missing values were censored at the time such missingness occurred. “Early deaths excluded” indicates analyses excluding deaths that occurred within 3 months, 6 months, 1 year, or 2 years after baseline.

| **Percentile of grip strength** | **Female** | **Male** |
| --- | --- | --- |
| 60th percentile | 1.15 (1.08, 1.24) | 1.12 (1.05, 1.23) |
| 40th percentile | 1.39 (1.21, 1.63) | 1.20 (1.09, 1.34) |
| 20th percentile | 1.75 (1.39, 2.18) | 1.41 (1.19, 1.67) |
| 0th percentile | 2.35 (1.85, 2.97) | 2.17 (1.79, 2.72) |

**Table S6. Sensitivity analysis of the dose–response relationship between grip strength and all-cause mortality using NICE g-formula models with restricted cubic splines, South Korea, 2006-2022**
NICE g-formula models incorporating restricted cubic splines for grip strength were fitted, with the 80th percentile used as the reference value. Estimates are presented as risk ratios (RRs) with 95% confidence intervals for selected percentiles of the grip strength distribution, stratified by sex.

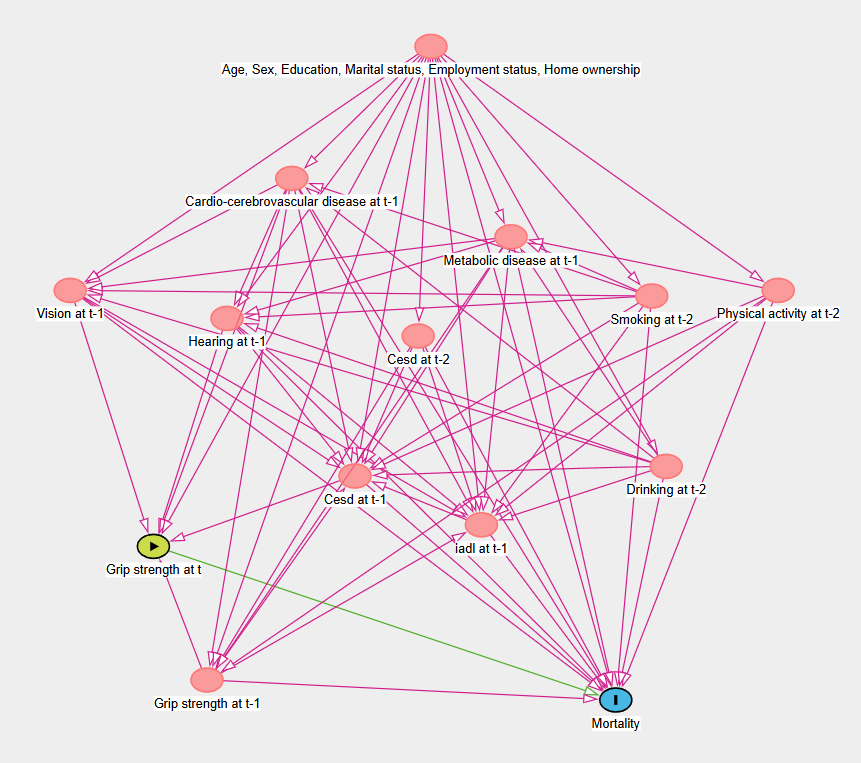

**Figure S2. Directed acyclic graph (DAG)**

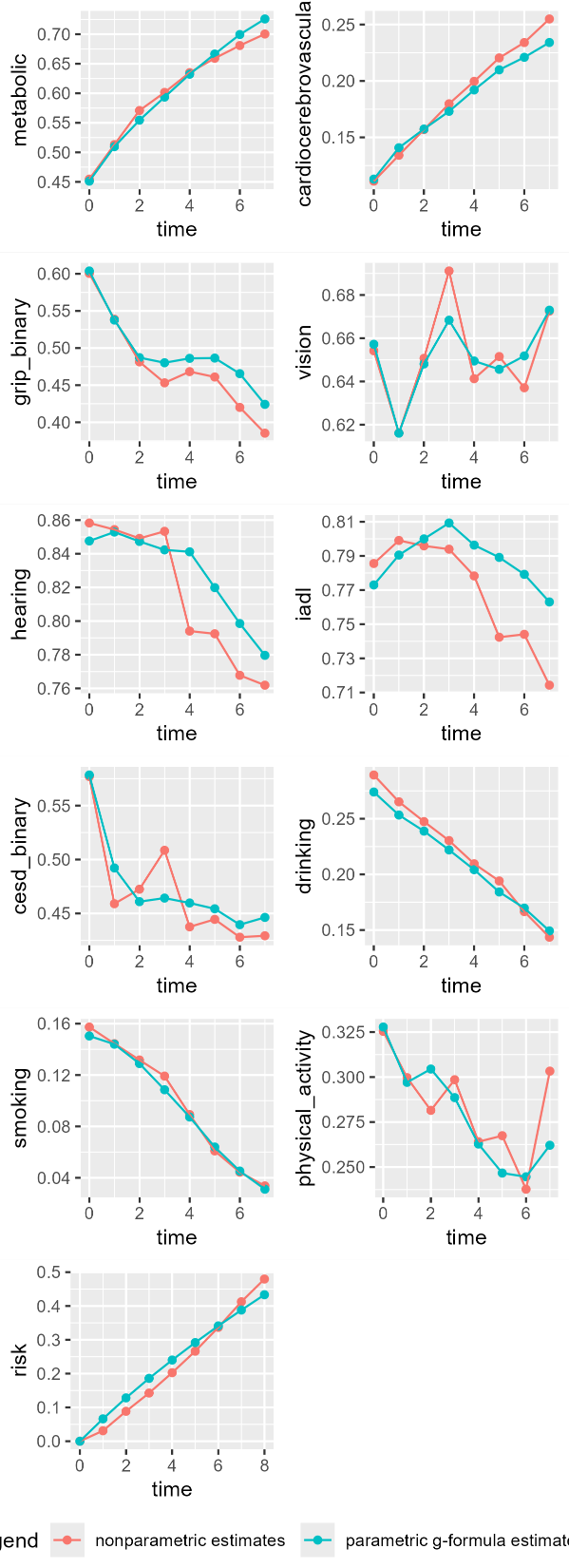

**Figure S3. Observed and model-based natural course trajectories from the NICE g-formula models, South Korea, 2006-2022**
Observed (nonparametric) estimates and model-based estimates from the parametric g-formula under the natural course using the non-iterative conditional expectation (NICE) approach. The figure compares trajectories of time-varying covariates and the outcome (labeled as “risk”) across follow-up waves to assess model fit. Because all variables are binary, the y-axis represents the proportion of participants with the corresponding condition at each time point. Close agreement between observed and model-based estimates indicates adequate model fit.

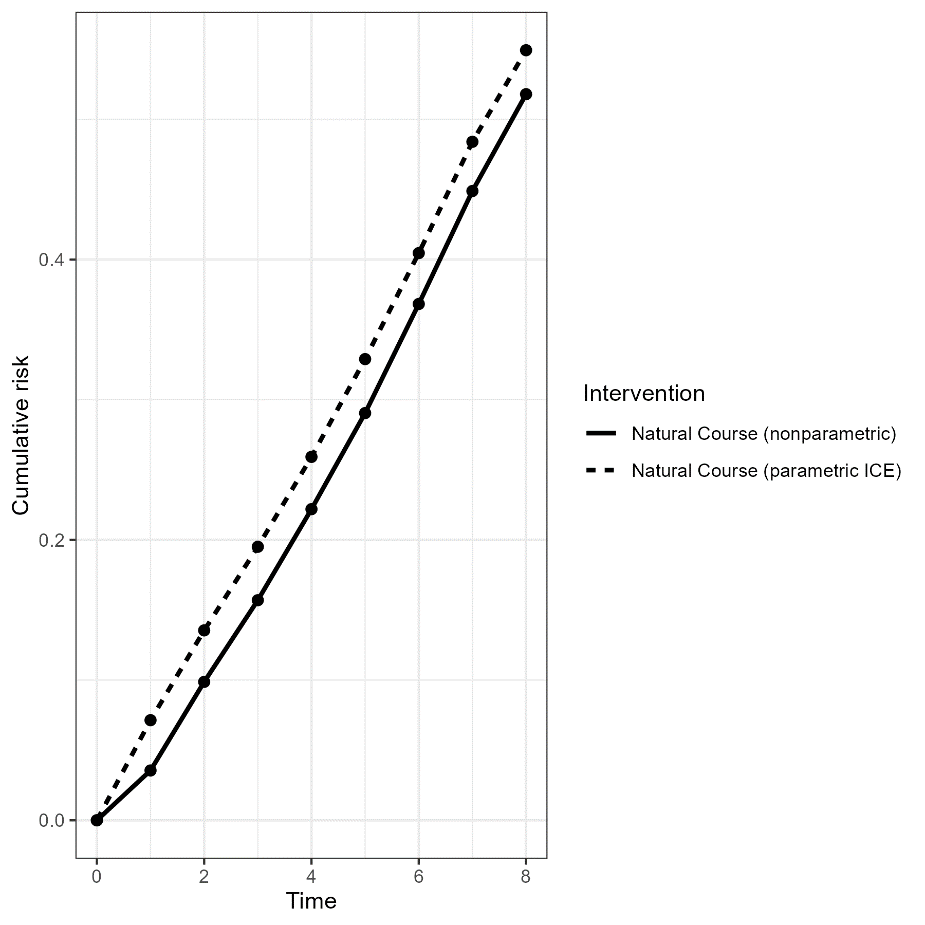

**Figure S4. Observed and model-based natural course trajectories from the ICE g-formula models, South Korea, 2006-2022**
Observed cumulative mortality risk and model-based estimates under the natural course using the iterative conditional expectation (ICE) implementation of the parametric g-formula. Agreement between the curves indicates that the fitted ICE models adequately reproduced the observed outcome trajectory.

1.	VanderWeele TJ. Optimal approximate conversions of odds ratios and hazard ratios to risk ratios. *Biometrics*. Sep 2020;76(3):746–752. doi:10.1111/biom.13197

2.	Levine SZ. Evaluating the seven-item Center for Epidemiologic Studies depression scale short-form: a longitudinal U.S. community study. *Soc Psychiatry Psychiatr Epidemiol*. Sep 2013;48(9):1519–26. doi:10.1007/s00127-012-0650-2
